# An integrated likelihood-based score for interpretation of heterozygous *KCNQ2* variant dysfunction

**DOI:** 10.64898/2026.12.21.26371066

**Authors:** Qianyi Shen, Cindy Zhang, Mohammad Al-shinnag, Chek-Ying Tan, Manny Jacobs, Zornitza Stark, Frederick P. Roth, Jamie I. Vandenberg, Chai-Ann Ng

## Abstract

Functional assays can help resolve variants of uncertain significance (VUS), but most rely on a single readout. Ion-channel dysfunction is multidimensional, so requires integrating several biophysical parameters into one calibrated measure of evidence. Mutations in *KCNQ2* are a major cause of neonatal-onset epilepsy, yet more than half of the over 1100 ClinVar missense *KCNQ2* variants are classified as VUS or have conflicting interpretations. We developed a calibrated, high-throughput patch-clamp assay for *KCNQ2* variants, aligned with ClinGen SVI recommendations. Using an inducible double Flp-In HEK293 platform, we co-expressed each variant with wild-type *KCNQ2* and wild-type *KCNQ3* to model heterozygous Kv7.2/Kv7.3 channels. Current density, voltage of half-maximal activation, activation slope and deactivation kinetics were measured for 54 independently curated reference missense variants (23 benign / likely benign; 31 pathogenic / likely pathogenic). These four readouts were integrated into a Mahalanobis distance functional score, which separated the reference classes with an area under the receiver operating characteristic curve of 0.96, and was calibrated using log-likelihood ratios to assign graded BS3 and PS3 evidence. For abnormal variants, the signed Z score, calculated from the average of three readouts, assigned the direction of effect (gain or loss of function), matched the published direction for 22/22 pathogenic controls and 3/5 clinical variants. This assay converts multidimensional Kv7.2/Kv7.3 dysfunction into graded evidence for clinical interpretation, and its direction calls may inform mechanism-based treatment.

**Teaser Text:** Variants of uncertain significance in ion-channel genes can be characterized by patch-clamp data spanning multiple readouts. We integrated four readouts into one calibrated score that assigns graded BS3/PS3 evidence to help reclassify variants. Our assay also informed the direction of effect (loss or gain of function) for heterozygous *KCNQ2* variants.

## Introduction

Genetic testing has transformed the diagnosis of many Mendelian disorders, including genetic epilepsies^1^. Many identified variants, however, remain classified as variants of uncertain significance (VUS) due to lack of sufficient population, segregation, and clinical evidence to support confident classification, hindering clinical decision-making^2,3^. In genetic epilepsies, interpretation is further complicated by genetic, phenotypic, and allelic heterogeneity^4^, which can obscure the relationship between genotype, molecular mechanism, and clinical presentation. As a result, VUS classifications contribute to diagnostic uncertainty, limit genotype-informed counseling, and may delay access to mechanism-informed precision medicine^5^.

Pediatric epilepsy has a substantial genetic contribution, with monogenic causes identified in ∼1 per 2000 live births^6^. Among the more than 1000 genes associated with monogenic epilepsy, *KCNQ2* is a major neonatal epilepsy gene^7,8^. Pathogenic variants in *KCNQ2* are associated with a phenotypic spectrum that ranges from self-limited neonatal epilepsy (SeLNE), characterized by neonatal-onset seizures that typically remit during infancy with generally favorable neurodevelopmental outcome, to developmental and epileptic encephalopathy (DEE), a severe disorder associated with early-onset seizures and persistent neurodevelopmental impairment^9^.

*KCNQ2* encodes the voltage-gated potassium channel subunit Kv7.2, which predominantly forms heterotetrameric channels with Kv7.3, encoded by *KCNQ3*, to generate neuronal M-current^10^. These channels are enriched at the axon initial segment and nodes of Ranvier, where they regulate subthreshold excitability and influence action potential initiation and propagation^11,12^. Pathogenic *KCNQ2* variants disrupt channel function through diverse mechanisms. Loss-of-function (LoF) variants, including truncating variants and missense variants that impair trafficking, expression, or gating, are typically associated with SeLNE through haploinsufficiency or partial reduction of M-current^13^. Dominant-negative missense variants are more frequently associated with DEE, where the mutant subunit perturbs the function of co-assembled wild-type (WT) subunits. Gain-of-function (GoF) variants have also been reported and can cause neurodevelopmental phenotypes with or without epilepsy^14,15^. Defining the magnitude and direction of variant-specific channel dysfunction is therefore important for understanding disease mechanism, genotype-phenotype relationships, and the potential for mechanism-informed therapeutic strategies.

Two methodological challenges remain incompletely addressed for interpretation of variants in neuronal ion channels. First, ion-channel dysfunction is multidimensional, and the same gene can cause distinct disorders depending on how channel function is altered. For example, in sodium channel *SCN1A*, LoF variants commonly cause Dravet syndrome, whereas GoF variants are associated with early infantile DEE^16^. In *SCN2A*, LoF variants correspond to autism and intellectual disability, whereas GoF variants cause early infantile epilepsy^17^. In each case, the net effect on channel function arises from changes across several biophysical properties, not from one property. Individual parameters such as current density can identify specific mechanisms^18,19^, but relying on a single readout may miss combined or subthreshold abnormalities that only become apparent across multiple features. The second challenge concerns translating functional readout into clinical evidence. The Clinical Genome Resource (ClinGen) Sequence Variant Interpretation (SVI) Working Group recommendations for PS3/BS3 summarize assay performance at a binary normal/abnormal threshold^20^. This approach is useful for estimating overall assay performance but provides limited resolution for variants near classification boundaries and does not fully exploit the Bayesian structure underpinning the evidence strengths of American College of Medical Genetics and Genomics and Association for Molecular Pathology (ACMG/AMP). Continuous calibration using log-likelihood ratios (LLRs) has been applied to many multiplexed assays of variant effect (MAVEs)^21–24^ and computational predictors^25^. This approach allows scores to be mapped to graded PS3 or BS3 evidence with strength from supporting to very strong. It also defines an indeterminate range between normal and abnormal functional distributions in which no evidence is assigned, thereby accounting for biological and experimental variability.

Here, we developed a calibrated high-throughput automated patch-clamp assay for *KCNQ2* variants aligned with ClinGen SVI recommendations for controls and evidence strength^20,26^. Using an optimized inducible double Flp-In HEK293 system, we modeled heterozygous *KCNQ2* variant expression in the presence of *KCNQ3*, thereby assessing function in a heteromeric Kv7.2/Kv7.3 channel context. We characterized 54 independently curated reference missense variants, comprising 23 benign or likely benign (B/LB) controls and 31 pathogenic or likely pathogenic (P/LP) controls. We assayed current density, activation gating, and deactivation kinetics and then integrated these parameters into a Mahalanobis distance (MD) based multivariate functional score. We further assessed the score using area under receiver operating characteristic curve (AUC) and calibrated it using continuous log-likelihood ratio modeling to enable graded BS3 and PS3 evidence assignment. For variants with abnormal function, we assigned the direction of effect (LoF or GoF) with a signed Z score. Finally, we applied the calibrated assay to clinical *KCNQ2* variants from a diagnostic testing cohort.

## Materials and methods

### Selection of *KCNQ2* variant controls

Variants were annotated and experimentally studied using the MANE Select *KCNQ2* transcript ENST00000359125.7 (NM_172107.4). The co-expressed WT *KCNQ3* transcript is ENST00000388996.10 (NM_004519.4). All variants were analyzed <APPLE-converted-space>using the</APPLE-converted-space> GRCh38 (hg38) genome build. Candidate control variants were curated and classified according to ACMG/AMP guidelines^27^. Population frequency data were obtained from gnomAD v4.0.0 as the grpmax filtering allele frequency, excluding the Amish subpopulation in gnomAD. BA1 and BS1 were applied when the observed allele frequency was more than 5% and 0.002%, respectively. Every benign/likely benign candidate variant carried BA1 or BS1. Pathogenic candidates were selected from ClinVar based on the classification recorded in November 2023. They were further curated using PS1, PS2, PS4, PM1, PM2, PM5, PP2 and PP3. PP3 and BP4 were assigned from REVEL scores using the ClinGen recommendations for PP3^25^ with evidence strength capped at moderate with supporting: 0.64-0.77 and moderate: 0.77-0.93. Functional evidence (BS3/PS3) was not applied to any control variant during classification as per the ClinGen SVI work group guidance, and only missense variants were included. The final control variants include 23 B/LB and 31 P/LP variants (See Table S1).

### Clinical variants

Eighteen *KCNQ2* missense variants identified in patients tested by Victorian Clinical Genetics Services (VCGS) were assayed with the same protocols and analyzed with the same pipeline. Seven of the eighteen were P/LP variants that had also been observed in VCGS patients. The remaining 11 were novel clinical variants and were used as an independent set.

### Cell line generation and cell culture

Flp-In T-REx HEK293 cells (Thermo Fisher Scientific, Scoresby, VIC, Australia, cat. #R78007) were cultured, passaged and harvested as described previously^28^. To model heterozygous *KCNQ2* variant expression with an equivalent copy number of *KCNQ3*, we used a double Flp-In strategy developed by *Jensen et al.*^29^ for stable multi-gene integration into a single genomic FRT site. Briefly, pcDNA5/FRT_hygro_-fs and pcDNA5/FRT_puro_-fs plasmids were used to achieve integration of two expression constructs. Frameshift sequences within the resistance gene translation region on the two vectors promote tandem arrangement of the puromycin- and hygromycin-resistance plasmids at the genomic FRT locus. Tetracycline-inducible promoter from pcDNA^TM^/FRT/TO (Thermo Fisher Scientific, cat. # V652020) was cloned into the frameshift plasmids through SnaBI/AflII to generate pcDNA5/FRT/TO/_Hygro_-fs and pcDNA5/FRT/TO/_Puro_-fs vectors for WT and variant cell-line generation. WT *KCNQ2* cDNA was cloned into pcDNA5/FRT/TO/_Hygro_-fs and designed with two segments separated by restriction sites (NheI, BsrGI, and HindIII) to facilitate variant subcloning. A Kozak sequence (GGCACC) was inserted immediately upstream of the ATG start codon. A second WT *KCNQ2* copy, also preceded by a Kozak sequence, was inserted into the same vector downstream of an internal ribosomal entry site (IRES2) using BamHI/EcoRV. Two copies of WT *KCNQ3* cDNA were cloned into pcDNA5/FRT/TO/_Puro_-fs using the same design, with a Kozak sequence upstream of each coding sequence and an IRES2 element separating the two copies. Each variant was subcloned into the first (upstream) *KCNQ2* copy, so that each variant cell line expresses one variant and one WT *KCNQ2* copy together with two *KCNQ3* copies; the WT reference line carries WT sequence in both *KCNQ2* positions. Molecular cloning, plasmid synthesis, and sequence verification were performed by GenScript Inc. (Piscataway, NJ). For stable-cell-line generation, 100 ng of each expression plasmid was co-transfected with 1800 ng pOG44 Flp-Recombinase Expression Vector (Thermo Fisher Scientific, cat. #V600520) into host HEK293 cells using Lipofectamine 3000 (Thermo Fisher Scientific, cat. #L3000015) according to the manufacturer’s instructions. Stable cell lines were selected in DMEM medium (Thermo Fisher Scientific, cat. #10566024) supplemented with 10% fetal bovine serum, 10 µg/mL blasticidin (InvivoGen, San Diego, CA, cat. #ant-bl-1), 100 µg/mL hygromycin (Thermo Fisher Scientific, cat. #10687010), and 0.25 µg/mL puromycin (Gibco, Thermo Fisher Scientific, Scoresby, VIC, Australia, cat. #A11138-03). Cells were maintained at 37 °C in a humidified incubator with 5% CO_2_. For electrophysiology experiments, Kv7.2/Kv7.3 expression was induced with 20 ng/mL doxycycline (Merck Life Science, Bayswater, VIC, Australia, cat. #D9891) for 48 h before recording, and harvested by Accutase (Merck Life Science, cat. #A6964) on the experiment day.

### Automated patch-clamp protocol

Outward potassium currents were recorded at 21°C on a SyncroPatch 384PE automated patch-clamp platform with 384 recording channels (Nanion Technologies, Munich, Germany). Each experiment comprised 10 variant cell lines together with WT and non-transfected negative-control cell lines, each allocated 32 wells (12 lines × 32 wells) of an S-type NPC-384 chip (Nanion Technologies). The internal solution contained (in mM): 10 NaCl, 50 KCl, 10 HEPES, 60 KF, 10 EGTA, and 2 Mg-ATP (pH 7.2, adjusted with KOH)^30^. The external solution contained (in mM): 140 NaCl, 5 KCl, 2 CaCl_2_, 1 MgCl_2_, 10 HEPES, and 5 glucose (pH 7.4, adjusted with NaOH). Divalent-free solution was external solution prepared without CaCl**_2_** and MgCl**_2_**, and seal-enhancer solution was external solution containing 10 mM CaCl**_2_** and 1 mM MgCl**_2_**. Whole-cell currents were sampled at 5 kHz, and command potentials were corrected for a liquid junction potential of 6 mV.

Steady-state activation was assessed with 1,000 ms depolarizing steps from −80 mV to +30 mV in 10 mV increments, delivered from a holding potential of −80 mV and followed by a step to −30 mV for 250 ms to measure tail currents. Tail-current amplitudes were normalized to the maximum response (0%–100%) and fitted with a Boltzmann function (Equation 1):

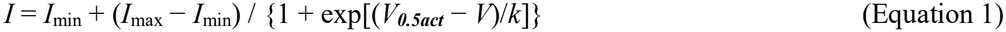

where *I* is the current, *I**_max_*** the maximum current, *I*_min_ the lower asymptote (constrained to 0%–5% of *I*_max_), *V* the test potential, *V**_0.5act_*** the voltage of half-maximal activation, and *k* the slope factor.

Current density (CD) was obtained from the same activation protocol. The peak current amplitude was measured 1 s into the step from −80 mV to −30 mV, then divided by the cell capacitance (*C_slow_*) reported by the instrument and expressed in pA/pF.

Deactivation was assessed by depolarizing cells to +30 mV for 1,000 ms, followed by a 1,000 ms step to −30 mV. The ratio of remaining current (RoR) was calculated from the current amplitudes measured 2 ms and 202 ms after the onset of the −30 mV step, i.e., the fraction of the initial tail current remaining 200 ms later (Equation 2):

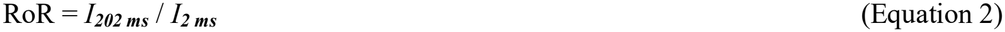

Each variant was recorded in same-day technical replicates from the same cell batch and in an independent experiment performed on a different day with a separate cell batch to reach the target sample size and ensure reproducibility.

### Statistical analysis of automated patch-clamp data

Recordings were analyzed with DataControl384 V3.2 (Nanion Technologies), Microsoft Excel, MATLAB R2022b (MathWorks), and GraphPad Prism 10. Recordings were retained for analysis when seal resistance was ≥500 MΩ, cell capacitance was 2–50 pF and series resistance was <15 MΩ. These criteria were applied before analysis of activation or deactivation. In addition, recordings from cell lines annotated during culture as contaminated or not for use were removed by a pre-specified rule.

Non-expressing cells were excluded before analysis using a high-potassium protocol. Cells were repeatedly stepped from −80 mV to +40 mV and then to −120 mV, while the extracellular solution was switched to one containing 25 mM KCl (other ingredients unchanged). The inward current at the start of the −120 mV step was measured before and after the switch, and cells were retained when ΔI was more negative than −100 pA (Equation 3):

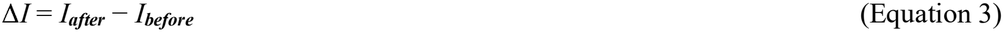

where *I**_after_*** and *I**_before_*** are the inward current amplitudes recorded in high-potassium and in standard external solution, respectively.

Assay variability was characterized in a pilot experiment comprising five 384-well plates of WT recordings (n = 1,193 cells passing quality control). Raw current density was not normally distributed, so values were transformed with a Box–Cox transformation (Equation 4) before mean- and standard-deviation-based statistics were applied:

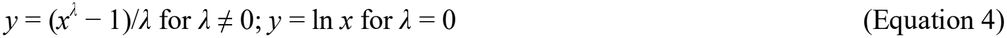

where *y* is the transformed and *x* the raw current density, and *λ* is the power parameter. A value of *λ* = 0.01 was estimated from the pooled WT current densities of the five pilot plates (n = 1,193 cells) using the What-If Analysis tool in Microsoft Excel with a maximum correlation between the transformed current densities and the corresponding normal quantiles (r = 0.997). The same λ was applied to every plate.

Transformed current density was then divided by the plate-specific WT mean of the transformed values for every cell, yielding normalized current density. The activation slope factor and RoR were normalized to their plate-specific WT means in the same way to produce normalized slope, and normalized RoR. *V**_0.5 act_*** was expressed as the difference from the plate-specific WT mean (Δ*V**_0.5 act_***). Boltzmann fits were accepted when *R*^2^ ≥ 0.99 and the standard error of the slope factor estimated from the asymptotic covariance of the fit, was ≤ 1.5 mV.

The sample size required per variant was estimated from the normalized WT reference distribution. The number of cells needed to detect a difference of 0.25 in normalized current density from WT with 90% power at a two-sided α of 0.05 was calculated as in Equation 5:

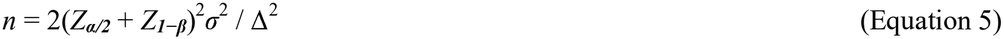

where *n* is the number of cells required per group, *Z**_α/2_*** = 1.96 is the standard normal deviate for a two-sided α of 0.05, *Z**_1−β_*** = 1.2816 is the deviate corresponding to 90% power, σ = 0.374 is the standard deviation of normalized WT current density, and Δ = 0.25 is the difference to be detected, expressed in the same normalized units. This gives 48 cells per variant.

Variant-level values (Table S2) were calculated as the arithmetic mean of the normalized per-cell values across all plates and recording days.

### Conversion of patch-clamp data to a functional score and evaluation

For each variant, the four-dimensional feature vector comprised mean normalized CD, Δ*V*_0.5act_, normalized activation slope, and normalized RoR. Mahalanobis distance was calculated relative to the centroid of the WT and B/LB reference distribution using its variance–covariance matrix, as shown in Equation (6 & 7). The reference comprised 24 variant-level points (the WT mean and 23 B/LB variant means), so the covariance reflects between-variant variation, and its pseudo-inverse was used. Unlike an unscaled Euclidean distance, this metric accounts for differences in feature variance and correlations among electrophysiological parameters. Larger values therefore indicate greater multivariate deviation from the normal functional reference distribution. The reference centroid and variance–covariance matrix are provided in Table S3 to permit independent calculation of the score. The Mahalanobis distance analysis was performed in MATLAB R2022b.

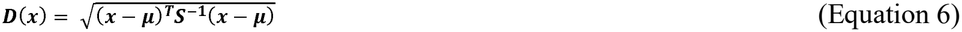

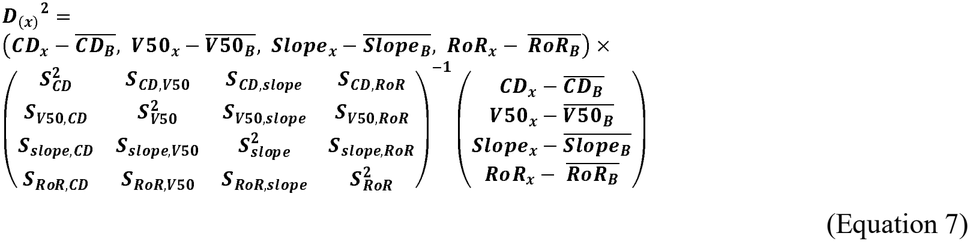

Where *D*(*x*) is the distance value of individual variant, *x* stands for the four-parameter vector of the variant, *µ* is the centroid of WT and B/LB reference distribution, and *S* is the variance-covariance matrix of WT and B/LB reference.

Discrimination of the 31 P/LP from the 23 B/LB reference variants was assessed by ROC analysis using perfcurve (Statistics and Machine Learning Toolbox, MATLAB R2022b).

### Quantitative calibration by log-likelihood ratio of pathogenicity

The calibration followed the density-ratio approach used for multiplexed assays of variant effect and previously applied to ion-channel automated patch-clamp data^21,31^. The Mahalanobis distance of each reference variant was used as its functional score for 23 B/LB and 31 P/LP variants. Probability densities were estimated separately for the two classes by Gaussian kernel density estimation, evaluated on a 200-point grid spanning the observed reference scores (MD from 0.39 to 17.54), with a shared fixed bandwidth of 0.69, close to the mean of the class-specific Silverman rule-of-thumb^32^ bandwidths (0.25 for B/LB and 1.16 for P/LP). At each grid point, LLR = log_10_[*f*_P_/*f*_B_], where *f*_P_ and *f*_B_ are the estimated P/LP and B/LB densities, with a small density floor (10^−5^ of a reference density) to avoid division by zero. The raw curve was smoothed with a 9-point moving average and made non-decreasing with Mahalanobis distance by a running maximum, which acts above 6.7, where the P/LP density rests on few variants. Scores outside the grid were assigned the value at the nearest grid end rather than extrapolated, and the log-likelihood ratio of every variant, including the 11 clinical variants, was read from the curve by linear interpolation without refitting. LLR thresholds for the strength of evidence were derived from the Bayesian formulation of the ACMG/AMP framework with a prior probability of pathogenicity of 0.1^26,33^, with likelihood ratios of pathogenicity of 2.1 (supporting), 4.3 (moderate), 18.7 (strong) and 350 (very strong), expressed as log_10_ values (0.32, 0.63, 1.27 and 2.54). The reciprocal values defined the benign thresholds. Scores with LLR between −0.32 and 0.32 were classified as indeterminate. The Mahalanobis distance and LLR for each variant are provided in Table S4.

### Signed Z score for variant effect direction

As the Mahalanobis distance score is direction-agnostic, a second stage was used to define the direction of functional change and was applied only for variants that received the PS3 evidence i.e. MD ≥ 3.64. Variants below this gate receive no directional call, and no B/LB reference variant passed it. For eligible variants, *z-*scores were calculated for normalized CD, *ΔV_0.5act_* and normalized RoR relative to the mean and standard deviation of the 23 B/LB variant means. Each *z* score was signed so that changes in the GoF direction (increased CD, left-shifted *ΔV_0.5 act_* and increased RoR) are positive and changes in the LoF direction (reduced CD, right-shifted *ΔV_0.5 act_* and reduced RoR) are negative. Because a GoF-direction shift of Δ*V_0.5act_* is negative in mV, its *z* score enters with the opposite sign (Equation 8).

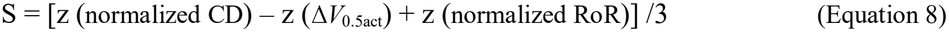

The signed Z score *S* is the mean of the three signed *z* scores; *S* > 0 indicates GoF and *S* < 0 indicates LoF change. Activation slope was not included in *S*, although it is part of the four-parameter Mahalanobis distance, as a change in slope has no fixed relationship with GoF or LoF.

### Curation of published electrophysiological direction

Published directions of effect were retrieved independently of our own data. On 28 October 2026 we searched PubMed, with no date or language restrictions, using the gene or protein name (*KCNQ2* or Kv7.2) combined with each variant in one-letter (e.g., R213Q) and three-letter (Arg213Gln) form, plus the terms “current”, “electrophysiology” or “patch-clamp”. The search, record screening and extraction of reported effects were performed by an AI agent (Claude Opus 5, Anthropic). Every supporting PMID (Table S5) was then checked programmatically for the exact variant string and reviewed by the authors. A direction label (LoF or GoF) was accepted when at least one primary voltage-clamp study of the exact *KCNQ2* variant reported it, either in explicit terms (gain or loss of function) or through unambiguous data such as reduced current density or a hyperpolarizing versus depolarizing shift measured in either homomeric or heteromeric configuration. Clinical phenotype was not used to grade or accept any label. Variants for which primary studies are missing or reported opposite directions were not labeled.

### Comparison of the direction call with published direction

Every variant with an abnormal Mahalanobis distance (MD ≥ 3.64) received a direction call, LoF or GoF, from its signed Z score. For variants with a published direction, we recorded whether the call agreed with it. For variants without a published direction, the call is reported as a prediction (Table S5; Figure 7).

### Curation of reported clinical phenotype

We curated reported phenotypes for the 42 P/LP and clinical variants from primary case reports, cohort studies and their supplementary tables (Table S6). The search was run on PubMed in November 2026 using each variant together with *KCNQ2*-associated phenotypes. The PMIDs and supplementary tables were downloaded for AI-assisted extraction and verified by the authors. Each affected individual was entered once in an individual-level ledger (Table S6), recording whether seizure onset was neonatal, seizure types, EEG findings and developmental outcome. We removed re-reports of the same person across publications, records superseded by a later per-patient supplement from the same study, and one-sentence secondary citations of another study’s patients. Only individually described people were counted; per-variant aggregate counts (such as cohort summaries and ClinVar submissions) were excluded because they lacked detailed phenotypes. Four reports that described a group of affected individuals from one pedigree were retained and are marked in the figure.

Individuals were assigned to one of three phenotype classes based on seizure-onset age and developmental outcome, using the self-limited and developmental and epileptic encephalopathy (DEE) categories of the ILAE classification^34,35^. 1. self-limited neonatal epilepsy: seizure remission with normal or near-normal development. 2. DEE with neonatal seizures: first seizure within the first month of life with developmental impairment. Onset in the “first month” or neonatal period was counted as neonatal. 3. Developmental encephalopathy without neonatal seizures: developmental impairment, with first seizure after the neonatal period. 4. Neurodevelopmental disorders (NDD) without seizures. 3 and 4 were combined into one class for analysis. Individuals lacking onset age or developmental outcome were recorded as unclassifiable and not counted. For each variant, the predominant class was the class containing the most classified individuals. Self-limited epilepsy was considered as mild phenotype and others were severe.

## Results

### Current density identifies a subset of pathogenic and likely pathogenic variants

To define assay reproducibility, we first characterized WT Kv7.2/Kv7.3 current and estimated the sample size required to identify a 25% change in current density per variant. The voltage-step protocol and representative WT current traces are shown in Figure S1A and B, and the non-expressing (negative) cell trace in Figure 2A. Current was measured at the 1 second point of –30 mV step, which minimizes endogenous outward currents in HEK293 cells. Current-density (CD) values from 1,193 WT cells measured across five 384-well plates were not normally distributed (Figure S1C and D), so values were Box–Cox transformed (λ = 0.01) and normalized to the same-plate WT mean. The normalized WT CD had a standard deviation of 0.374, from which a minimum of 48 cells per variant was needed to detect a difference of 0.25 in normalized CD with 90% power at a two-sided α of 0.05.

**Figure 1.**
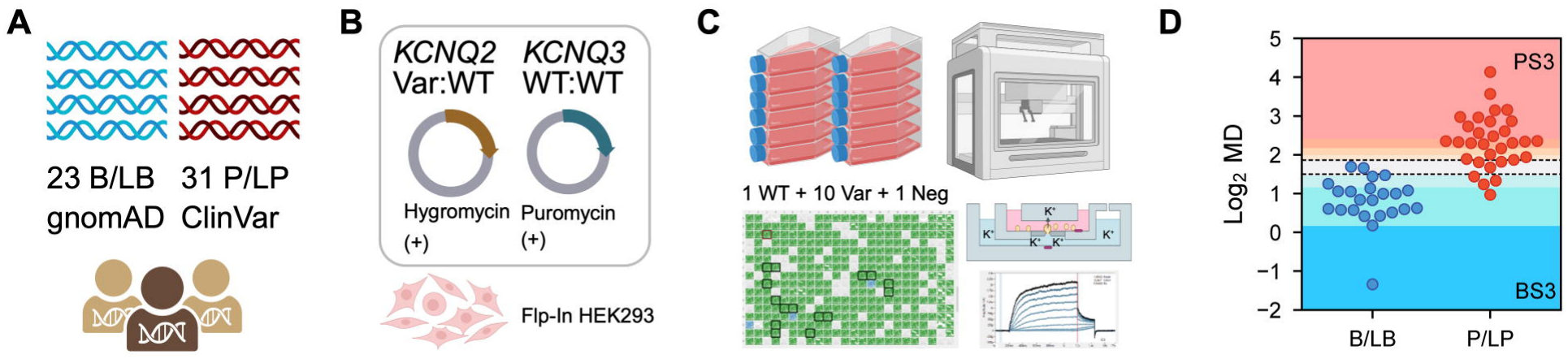
Assay design and analysis workflow. **(A)** The KCNQ2 assay was established by selecting control variants including 23 Benign and likely benign (B/LB) variants from gnomADv4.0.0 and 31 Pathogenic and likely pathogenic variants (P/LP) from ClinVar. (B) *KCNQ2* variants’ function was assessed by stable integration into Flp-In HEK293 cells in both heterozygous state (Var : WT) and heteromeric complex (2 *KCNQ2* : 2 *KCNQ3*) using an in-house optimized double Flp-In plasmids^29^. The stable cell lines were selected using hygromycin and puromycin. (C) Each experiment, 10 variant cell lines were batch-cultured and their outward potassium currents (*I*_km_) were recorded on automated patch-clamp together with wild type (WT) and negative (Neg) control cells. (D) Variant’s functional score was derived from measured electrophysiological properties using Mahalanobis distance and calibrated into graded functional evidence aligned with ACMG/AMP framework^26,33^. Dashed lines indicate the functional scores for PS3_supporting and BS3_supporting.

**Figure 2.**
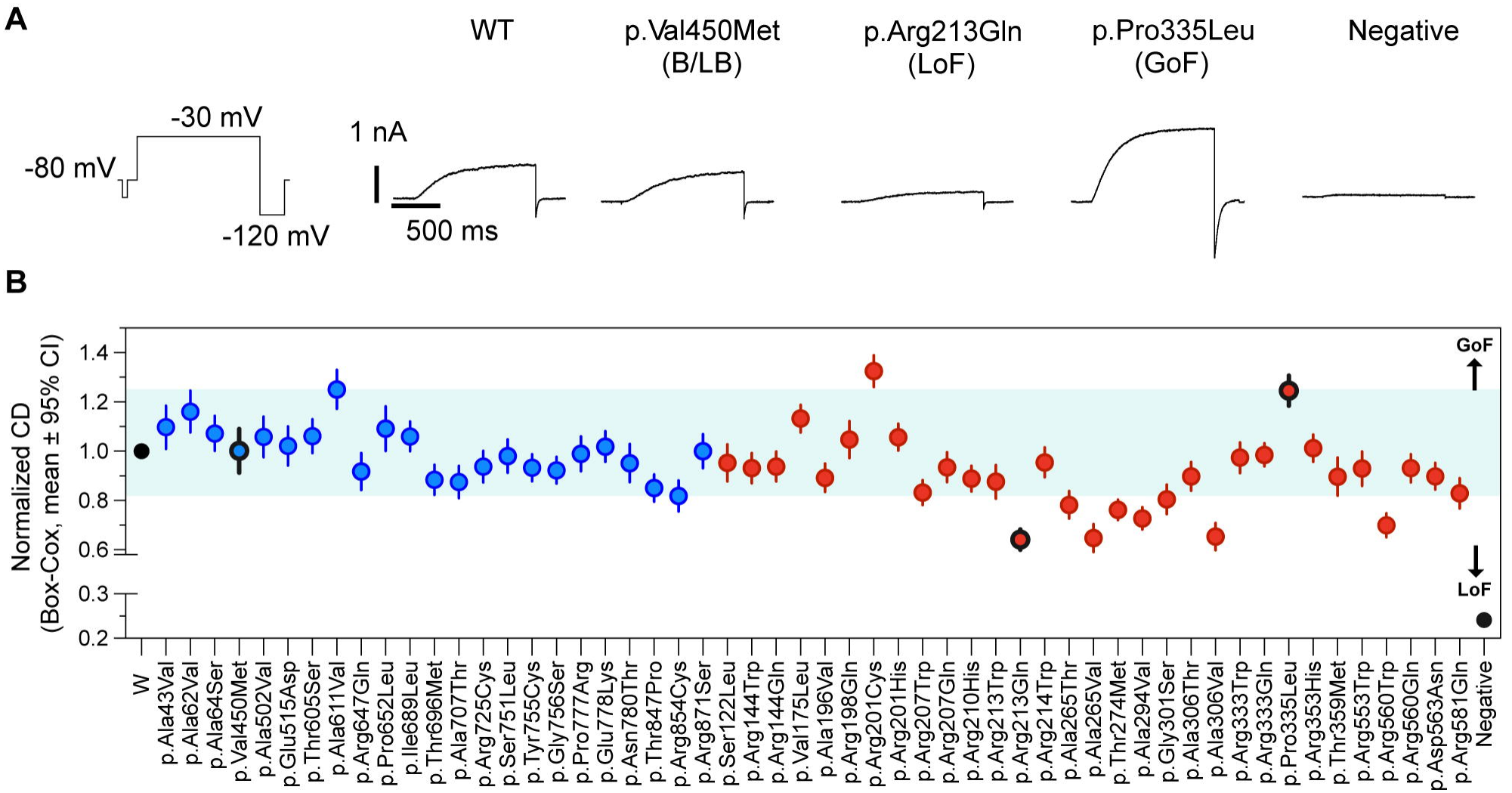
Measurement of current density for *KCNQ2* control variants. (A) Voltage-step protocol and representative current traces for WT, p.Val450Met (benign), p.Arg213Gln (loss-of-function, LoF), p.Pro335Leu (gain-of-function, GoF), and a negative control. (B) Summary plot of normalized current density recorded at –30 mV for 23 B/LB and 31 P/LP *KCNQ2* variants. Values were Box–Cox transformed and normalized to WT controls within each plate and are shown as mean ± 95% CI. Black-outlined circles indicate the variants shown in panel A. The shaded blue region denotes the normal CD range, defined by the range of B/LB control variants (0.82–1.25). Values above this range indicate GoF, whereas values below this range indicate LoF. See Table S2 for sample numbers.

We next recorded 23 B/LB and 31 P/LP control variants (Table S1). The voltage protocol and representative current traces for WT, a benign control variant (p.Val450Met), a LoF control variant (p.Arg213Gln), and a GoF control variant (p.Pro335Leu) are shown in Figure 2A. Normalized CD values measured at –30 mV are summarized in Figure 2B. The normal functional range for CD was defined as the range spanned by the B/LB control variant means (0.82–1.25; blue shaded area in Figure 2B). Variants with normalized CD values outside this interval were classified as functionally abnormal, with increased CD indicating GoF and reduced CD indicating LoF.

Nine of 31 P/LP variants showed abnormal CD. Of these, one showed increased current density consistent with GoF (p.Arg201Cys) and eight showed reduced current density consistent with LoF. Individual values are provided in Table S2. The remaining 22 P/LP variants had normal CD, so additional parameters were examined.

### Channel gating measurements improve discrimination of pathogenic and likely pathogenic *KCNQ2* variants

We next evaluated three gating-related parameters: the shift in the voltage of half-maximal activation relative to the plate WT mean (*ΔV_0.5act_*), which reflects the voltage required for channel activation; normalized activation slope, which reflects voltage sensitivity; and normalized RoR, which quantifies deactivation. The activation protocol and representative tail currents are shown in Figure 3A, Boltzmann fits in Figure 3B and *ΔV_0.5act_* in Figure 3C.

**Figure 3.**
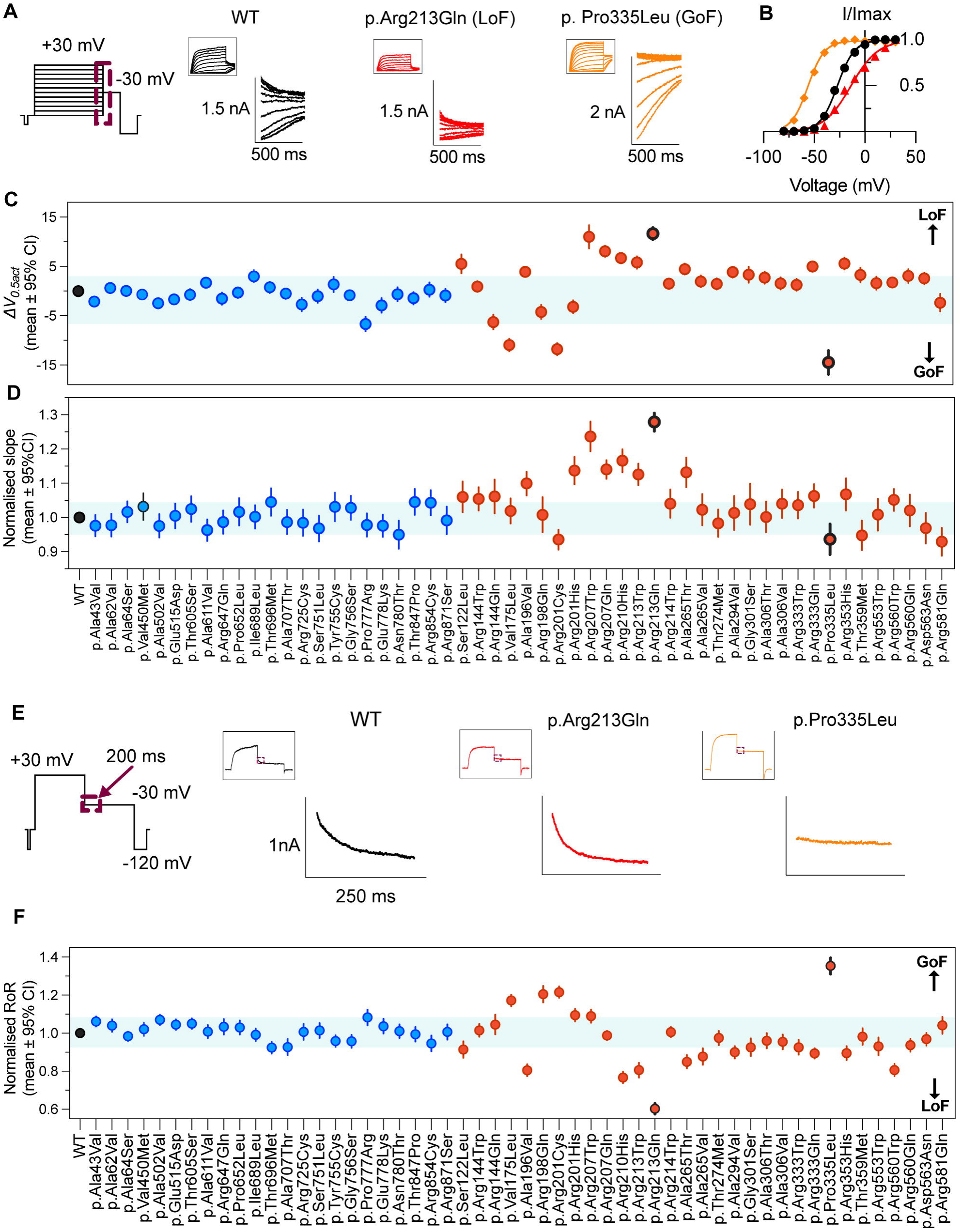
Voltage-dependent activation and deactivation of *KCNQ2* variants. (A) Voltage protocol used to assess channel activation. Cells were depolarized from −80 mV to +30 mV in 10 mV increments for 1 s, followed by a step to −30 mV to record tail currents. Representative current traces for WT, p.Arg213Gln, and p.Pro335Leu are shown, with the purple box highlighting the onset of the tail current. (B) Current amplitudes measured at the beginning of the −30 mV step were fitted with a Boltzmann function to derive *V_0.5 act_*. (C) Summary plot showing *ΔV_0.5act_* for B/LB and P/LP variants. Data are shown as mean ± 95% CI. The blue shaded region indicates the normal range, defined by the range of B/LB variants (−6.67 to 2.99 mV). Values above this range indicate a LoF direction, whereas values below this range indicate a GoF direction. (D) Summary plot of normalized activation slope. Data are shown as mean ± 95% CI. The blue shaded region represents the normal activation-slope range by B/LB variants (0.95 to 1.05). (E) Voltage protocol used to assess deactivation kinetics. Cells were first depolarized to +30 mV for 1 s and then stepped to −30 mV to record tail currents. The current at 200 ms after the onset of the tail current was divided by the initial tail current to calculate RoR. Representative current traces for WT, R213Q, and P335L are shown, with insets highlighting the first 200 ms of the tail current. (F) Summary plot of normalized RoR for B/LB and P/LP variants. Data are shown as mean ± 95% CI. The blue shaded region indicates the normal range (0.92–1.08). Values above this range indicate a GoF direction, whereas values below this range indicate a LoF direction. See Table S2 for sample numbers.

The normal range for Δ*V*_0.5act_, defined as the same range spanned by the B/LB variant means, was –6.7 to 3.0 mV. Of the 31 P/LP, 14 fell within this range, 3 showed a left-shifted activation midpoint consistent with GoF (p.Val175Leu, p.Arg201Cys, and p.Pro335Leu), and 14 showed a right-shifted activation midpoint consistent with LoF. The range for activation slope normalized to WT for B/LB variant is 0.95 to 1.05 (Figure 3D). Of the 31 P/LP variants, 13 were within the B/LB range, 14 were above the range indicating a lower voltage sensitivity for activation, and 4 were below the range reflecting a sharp voltage response (Table S2).

For deactivation, RoR was calculated as the ratio of tail current at 200 ms relative to the initial tail current amplitude and then normalized to WT (Figure 3E–F). The normal range for normalized RoR was 0.92 to 1.08. Of those P/LP variants, 14 fell within this range, 11 showed accelerated deactivation, consistent with LoF and 6 showed slower deactivation, consistent with GoF.

Across all gating parameters, 9 P/LP variants were abnormal for both activation midpoint and deactivation but had normal current density. An additional 8 P/LP variants showed abnormalities in at least one gating parameter despite normal current density. These data indicate that gating measurements identify a larger fraction of functionally abnormal P/LP variants than current density alone.

### Multivariate functional scoring improves separation of benign and pathogenic *KCNQ2* variant classes

Although individual electrophysiological parameters identified many abnormal P/LP variants, no single parameter captured all functionally abnormal variants. Five P/LP variants (p.Arg214Trp, p.Ala306Thr, p.Arg333Trp, p.Arg553Trp, and p.Asp563Asn) fell within the normal range for all four parameters, whereas three variants (p.Arg201Cys, p.Arg213Gln, and p.Ala265Thr) were abnormal across all four parameters, and 7 (p.Arg144Trp, p.Arg144Gln, p.Arg198Gln, p.Thr274Met, p.Ala306Val, p.Arg560Gln and p.Arg581Gln) were abnormal for only one. These findings highlight the limitations of assigning functional evidence based on individual parameters alone. Combined subthreshold abnormalities may be overlooked and do not provide a robust quantitative framework for assay calibration.

We investigated whether integrating the four parameters using the Mahalanobis distance would improve differentiation of B/LB and P/LP variants. B/LB variants and WT defined the reference distribution for normal function in four-dimensional electrophysiological space. The centroid of this distribution was defined by the mean of B/LB variants and WT. Figure 4A and B show the reference distribution and variants in three of the four dimensions (normalized CD, *ΔV_0.5act_* and normalized RoR).

**Figure 4.**
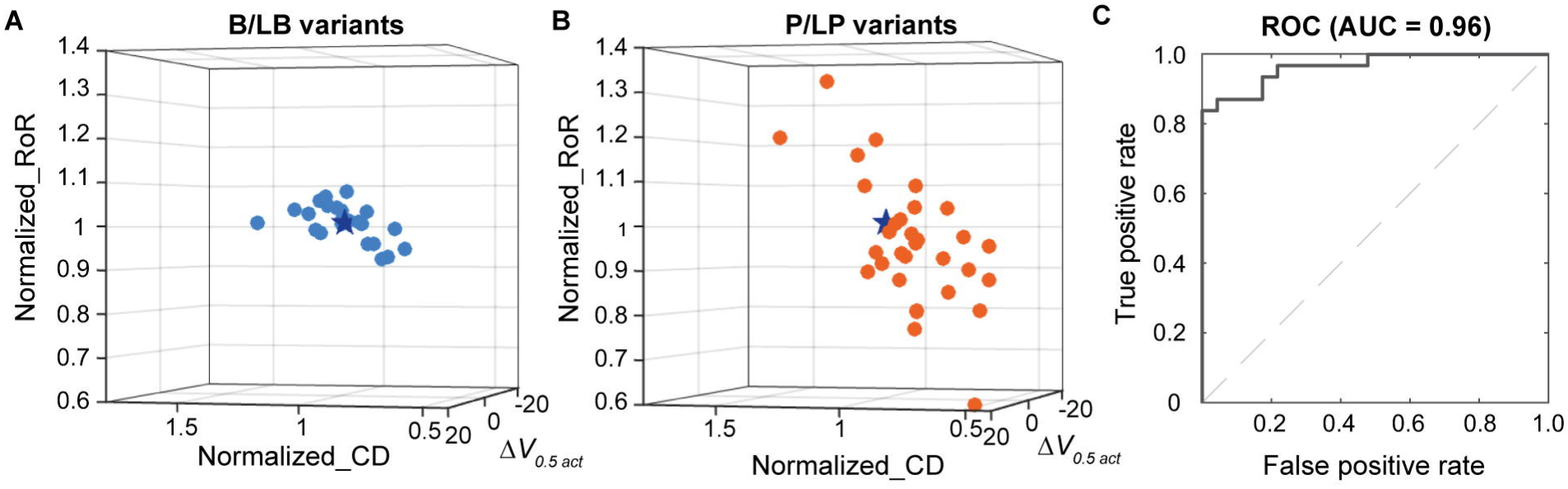
Control variants in Mahalanobis distance space and ROC analysis. (A–B) Three-dimensional scatter plots visualize the Mahalanobis distance analysis by displaying variant centroids based on normalized CD, *ΔV_0._*_5act_, and normalized RoR. Normalized activation slope is not shown here but was included in the four-parameter Mahalanobis distance model. The Mahalanobis distance space is parameterized using the WT and B/LB reference distribution, and the normal reference centroid is indicated by a star. (A) B/LB variants; (B) P/LP variants. (C) Receiver operating characteristic (ROC) curve for Mahalanobis distance-based binary classification. The assay achieved an area under the curve (AUC) of 0.96.

The distance values for each variant were then calculated as the multivariate distance from this benign reference distribution using the variance-covariance matrix derived from the control set (Table S3). Individual distance values are provided in Table S4. The Mahalanobis distance can separate P/LP from B/LB variants with an AUC of 0.96 (Figure 4C).

### The Mahalanobis distance-based score supports functional evidence calibration by log-likelihood ratio

To convert the distance into evidence within the ACMG/AMP framework, we used the log-likelihood ratio (LLR) approach developed for large-scale functional assays^21,31^. Kernel density estimates of the B/LB and P/LP control distances gave LLRs across the range of distances (Figure 5A). Each variant’s LLR was then mapped to a graded BS3 or PS3 evidence strength, or to an indeterminate range, using the thresholds of the ACMG/AMP Bayesian framework (Figure 5B; Table S4).

**Figure 5.**
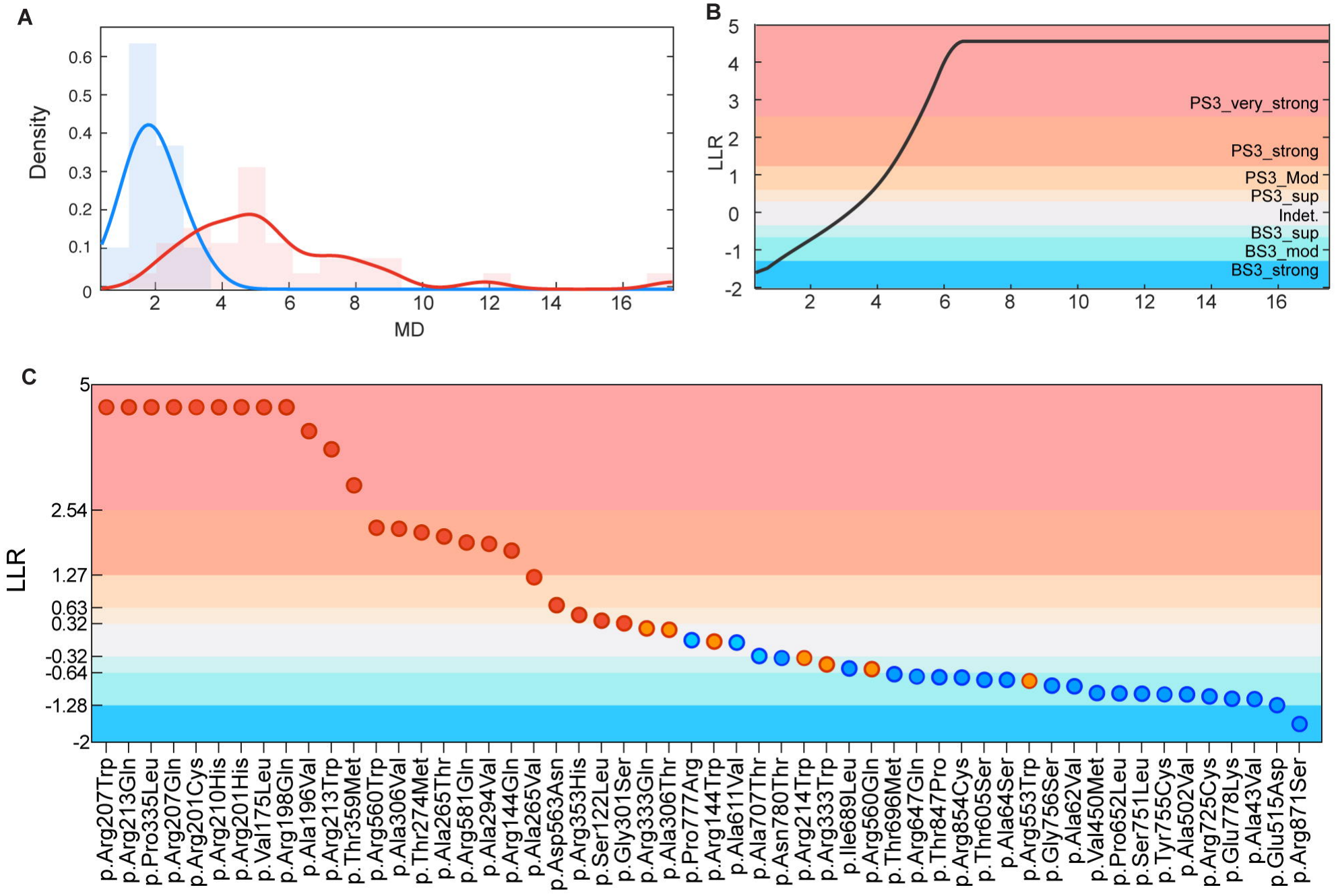
Calibration of the *KCNQ2* functional assay using a Mahalanobis distance-based functional score. (A) Kernel density estimates of B/LB and P/LP control variants across Mahalanobis distance values, overlaid on histograms showing the empirical distributions. (B) Log-likelihood ratio (LLR) as a function of Mahalanobis distance, with shaded regions indicating supporting (P), moderate (M), and strong (S) evidence levels in the BS3 and PS3 directions. (C) Distribution of control variants by log-likelihood ratio. Variants are ranked from high to low log-likelihood ratio and mapped to evidence-strength categories defined by the calibrated log-likelihood ratio framework. Thresholds correspond to BS3_strong (LLR ≤ −1.28), BS3_moderate (≤ −0.64), BS3_supporting (≤ −0.32), indeterminate evidence (−0.32 to 0.32), PS3_supporting (≥ 0.32), PS3_moderate (≥ 0.63), and PS3_strong (≥ 1.27). Although the PS3_very_strong threshold is shown at log-likelihood ratio ≥ 2.54, evidence assignment for this assay was capped at PS3_strong. Background shading indicates BS3_strong, BS3_moderate, and BS3_supporting regions from dark to light blue, the indeterminate region in gray, and PS3_supporting, PS3_moderate, and PS3_strong regions from light to dark orange. B/LB variants are shown as blue circles and P/LP variants as red circles; variants falling outside their expected evidence direction are shown in lighter shades.

Because calibration was based on the distance distributions of 54 control variants, the range of functional evidence was limited by the observed data. High distances were sparse and included a single extreme value (MD = 17.54), which made the kernel density estimate unstable in this region. We therefore constrained the LLR curve to be non-decreasing with increased distance by applying a running maximum. This took effect above distance about 6.7 and stabilized the estimate at the extreme value (LLR = 4.56 at 17.54). The LLR reached the PS3_very_strong threshold at MD 5.31, which 12 P/LP variants exceeded. As functional evidence is not intended to be used as stand-alone evidence for variant classification^20^, we capped pathogenic evidence at PS3_strong. At the lower end of the distribution (MD ≈ 0), the LLR did not reach the BS3_very_strong threshold, so benign evidence was limited to BS3_strong. Table S4 gives the resulting thresholds and each variant’s distance.

Individual LLR values for control variants were plotted in Figure 5C, ranked. Among the 31 P/LP variants, 19 met PS3_strong criteria, 2 met PS3_moderate criteria (p.Ala265Val and p.Asp563Asn), and 3 met PS3_supporting criteria (p.Ser122Leu, p.Gly301Ser and p.Arg353His). Three P/LP variants (p.Arg144Trp, p.Ala306Thr and p.Arg333Gln) fell within the indeterminate range, and four P/LP variants (p.Arg214Trp, p.Arg333Trp and p.Arg560Gln at BS3_supporting; p.Arg553Trp at BS3_moderate) fell within the BS3 region. Among the 23 B/LB variants, 1 met BS3_strong criteria (p.Arg871Ser), 17 met BS3_moderate criteria, and 2 met BS3_supporting criteria (p.Ile689Leu and p.Asn780Thr). Three B/LB variants, p.Ala611Val, p.Ala707Thr and p.Pro777Arg, fell within the indeterminate range (Table S4).

### Application to clinical variants supports calibrated *KCNQ2* functional evidence assignment

We next applied the calibrated assay to 11 *KCNQ2* variants identified in patients referred for diagnostic genetic testing. Consistent with the analysis of pathogenic controls, the 11 clinical variants showed heterogeneous mechanisms of dysfunction across CD (Figure 6A) and gating parameters (Figure 6B–D) rather than a single dominant abnormal parameter. When the Mahalanobis distance was applied and converted to LLR, 7 variants from the 11 were identified as abnormal and were assigned PS3 evidence, including 5 at PS3_strong, 1 at PS3_moderate, and 1 at PS3_supporting assignments. Notably, two of the PS3_strong variants, p.Gly281Glu and p.Thr277Ala, were normal for CD, *ΔV_0.5act_* and RoR and only marginally outside the normal range for activation slope, showing that the integrated score can detect dysfunction that no single parameter would classify as clearly abnormal. Three variants (p.Gly271Ser, p.Gly279Ser and p.Gln461Pro) fell within the indeterminate range and 1 variant (p.Gln286Glu) fell within the BS3 evidence range, supporting normal channel function under the conditions tested.

**Figure 6.**
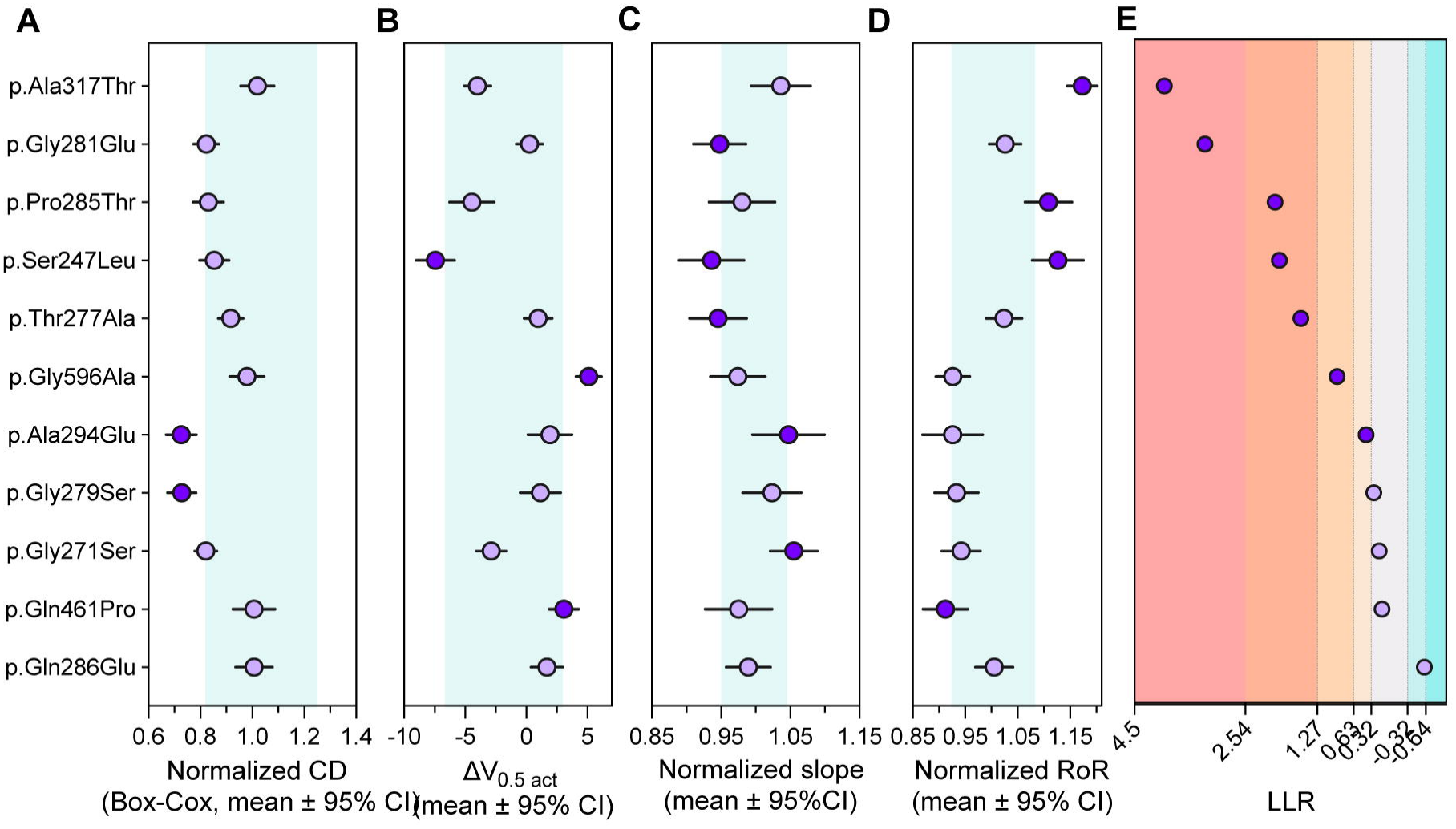
Functional assessment and classification of 11 clinical variants. (A–D) Electrophysiological properties of clinical variants provided by Victorian Clinical Genetics Services (VCGS), shown as (A) normalized CD, (B) Δ*V*_0.5act_, (C) normalized activation slope, and (D) normalized RoR. The blue shaded region indicates the normal range, defined by the range of B/LB controls. In panels A–D, marker color indicates whether each parameter falls within or outside the normal range: light purple denotes values within the normal range, and dark purple denotes values outside the normal range. (E) Functional evidence assignment for the 11 clinical variants based on Mahalanobis distance, shown as log-likelihood ratio and mapped to the corresponding evidence-strength categories. Dark purple indicates variants assigned PS3 evidence, and light purple denotes variants assigned indeterminate or BS3 evidence. Detailed sample numbers are provided in Table S2.

### Signed Z score defines the direction of variant functional effects

Although the Mahalanobis distance–LLR framework quantifies the extent of functional abnormality, it is a scalar parameter and does not distinguish LoF from GoF effects. We therefore calculated a signed Z score (S) for each variant as the mean of the direction-corrected Z scores of normalized CD, Δ*V*_0.5act_ and normalized RoR, relative to the B/LB reference distribution (Figure 7). We only defined the functional effect for variants that had abnormal Mahalanobis distance i.e. MD ≥ 3.64 in this study. 27 of 31 had a direction report in previous studies (Figure 7A). For the 22 P/LP variants, the S call agreed with the published direction: all 16 LoF variants had S < 0 and all 6 GoF variants had S > 0. For the 5 clinical variants with a published direction, the call agreed for 3 (p.Thr277Ala and p.Gly281Glu, LoF; p.Ala317Thr, GoF). The remaining two, p.Ser247Leu (S = 1.58) and p.Pro285Thr (S = 0.84), were published as LoF, but called GoF in our signed Z score. In both, current density was moderately reduced (z = −1.4 and −1.6), but *V_0.5act_* shifted in the hyperpolarizing direction (−7.4 and −4.5 mV) and deactivation was slowed (RoR z = +2.7 and +2.3). These two GoF-direction gating changes outweighed the reduced current in S. Overall, the direction call agreed with independent electrophysiology for 25 of 27 variants.

**Figure 7.**
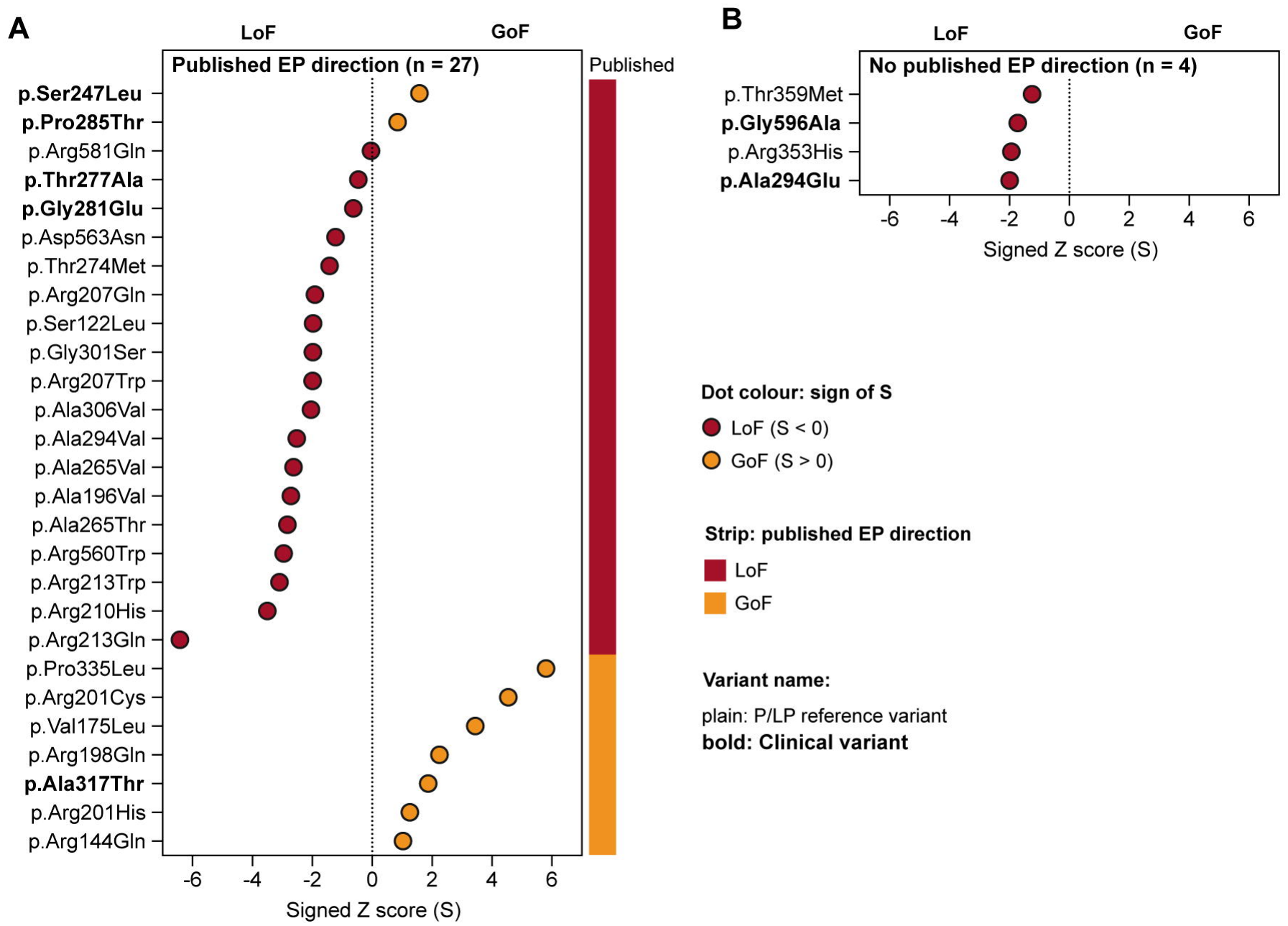
Signed Z scores indicate the functional direction of *KCNQ2* variants. The signed Z score (S) is the mean of the direction-corrected Z scores of normalized CD, Δ*V*_0.5act_ and normalized RoR, each calculated relative to the B/LB variants and sign-corrected to indicate gain-of-function with S > 0, loss-of-function with S < 0. (A) S for the 27 variants with Mahalanobis distance ≥ 3.64 (PS3_supporting or stronger) with published functional labels. (B) S for the abnormal variants passing Mahalanobis distance gate but unclear functional labels. The details of published functional direction are in Table S5.

The remaining four variants with abnormal Mahalanobis distances had no published direction but had LoF signed Z score: two P/LP variants (p.Thr359Met and p.Arg353His) and two clinical variants (p.Gly596Ala and p.Ala294Glu) (Figure 7B).

### Association of functional readouts with reported clinical phenotype

To test whether functional readouts were associated with clinical presentation, we compared the Mahalanobis distance and the signed Z score with phenotypes curated from the literature (Table S6). Phenotypes were available for 30 of the 31 P/LP variants and 4 of 11 clinical variants (Figure S2; Table S7). No B/LB variants had reported phenotypes. In total, 273 individuals were included: 110 self-limited neonatal epilepsy, 128 with DEE with neonatal seizures, and 35 with developmental encephalopathy or NDD without neonatal seizures.

Mahalanobis distance did not track reported phenotype. The proportion of individuals with a severe presentation was similar across the range of MD (Figure S2). The signed Z score was more informative. Severe presentations occurred at both ends of the signed Z score range, whereas mild presentations tended to cluster in the moderate LoF range. (Figure 8). Variants with strong LoF effects were mostly associated with DEE with neonatal seizures. GoF variants were likewise associated only with severe phenotypes, and they account for the majority of individuals presenting encephalopathy or NDD without neonatal seizures. Variants associated predominantly with SelNE all had moderate LoF effects, although DEE-associated variants also occurred in this signed Z score range.

**Figure 8.**
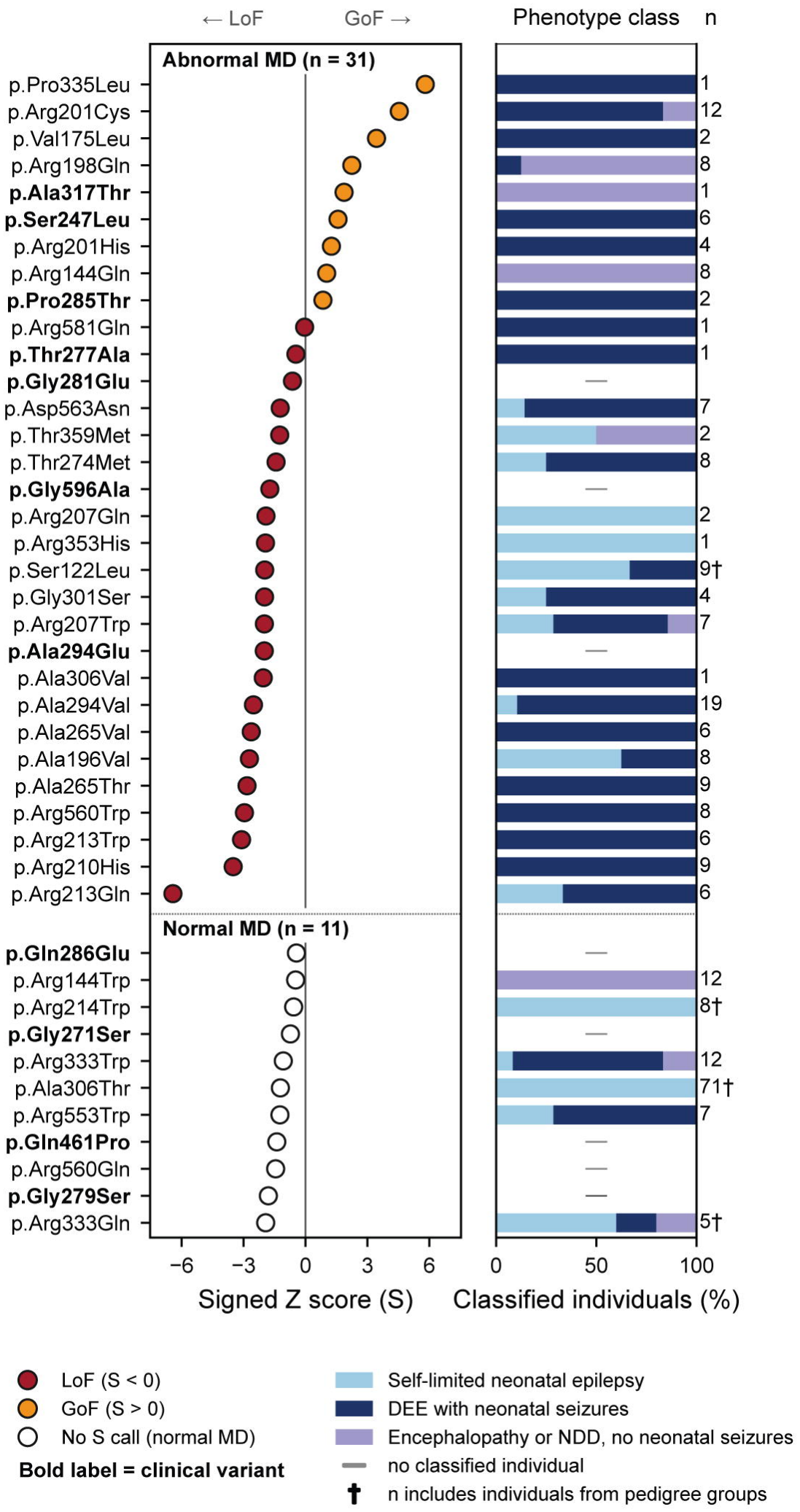
Signed Z score (S) against reported phenotype classes. Variants from P/LP reference and clinical set are included and separated as two groups. They are sorted within each group by signed Z score. Bars shown on the right panel are the proportion of each phenotype classes, with the overall numbers of individuals. See Table S7 for detailed phenotype class counts.

Among the six normal-MD variants with reported phenotypes, three were associated predominantly with SeLNE. The other three had severe phenotypes (p.Arg333Trp and p.Arg553Trp, DEE; p.Arg144Trp, encephalopathy or NDD without neonatal seizures).

## Discussion

In this study, we developed and calibrated a high-throughput automated patch-clamp assay for functional interpretation of *KCNQ2* missense variants in a heteromeric Kv7.2/Kv7.3 channel context. Using an inducible double Flp-In T-REx HEK293 model system, we measured current density, voltage-dependent activation, activation slope, and deactivation kinetics across curated B/LB and P/LP variants. Combining all four readouts into a Mahalanobis distance score achieved an AUC of 0.96, and LLR calibration converted this score into graded BS3 and PS3 evidence. Signed Z score from three readouts can correctly indicate the effect direction for 25 of 27 variants.

Current density alone classified only a subset of P/LP variants as abnormal, although many pathogenic variants have been reported to reduce M-current through LoF or dominant-negative mechanisms, heteromeric and homomeric channels ^13,14,30^. This does not appear to reflect a measurement problem as current density in our assay correlated with heterozygous Kv7.2/Kv7.3 recordings from a previous automated patch-clamp study for the 13 overlapping variants^30^ (Spearman ρ = 0.74; Table S8). The functional effect of a variant subunit scales with the number of mutant subunits incorporated into the channel, so the current reduction reported for homomeric channels is attenuated when variant Kv7.2 is co-expressed with wild-type Kv7.2 and Kv7.3, as in our assay^13,36^. In addition, heterologous expression does not reproduce the dynamic stoichiometry of native channels: *KCNQ2* expression is highest during fetal life, whereas *KCNQ3* expression increases with development, and channel composition may vary across neuronal compartments^37^. The contribution of a variant Kv7.2 subunit in developing neurons may therefore differ from that in this overexpressing system.

Voltage-dependent activation and deactivation kinetics added information that current density missed. Activation abnormalities appeared as shifts in *V_0.5act_* and/or as changes in slope factor. Right-shifted activation is expected to reduce channel opening at subthreshold voltages (LoF), and left-shifted activation to increase it (GoF)^38^. The *ΔV_0.5act_* values reported in this study were directionally concordant with the previous patch-clamp study for 9 of 13 overlapping variants^30,39^ (Spearman ρ = 0.84; Table S8), with no disagreement among variants with large shifts. Deactivation kinetics add a further dimension: faster deactivation may reduce sustained M-current during repetitive firing, and slower deactivation may increase current in repetitive firing^38^.

We have used the Mahalanobis distance to integrate readouts from electrophysiological measurement. This offers two advantages over classifying variants by counting single parameters. First, evaluating variants against the joint benign distribution measured in the same system may reduce the risk of overinterpreting an isolated change in one readout. Second, the continuous score allows evidence strength to be calibrated with LLRs under the Bayesian point-based framework^26,33^. The LLR calibration is widely applied in large-scale variant effect studies and variant effect predictors^40^, and has also been used to calibrate automated patch-clamp Z scores for *KCNH2*-related LQTS^31^. This Mahalanobis distance – LLR framework may also be applicable to other functional assays that measure multiple parameters and require calibration of functional evidence for variant interpretation.

The Mahalanobis distance is direction-agnostic, so we used signed Z score to assign direction for abnormal variants. The signed Z score was concordant with the published direction for 25 of 27 variants in this study. The two exceptions, p.Ser247Leu and p.Pro285Thr, were reported as LoF ^41,42^, but called GoF here. They both combined left-shifted activation and/or slower deactivation with current density near the lower end of the benign range, i.e., the gating changes outweighed the modest current reduction in calculating the signed z-score. Variants with mixed functional profiles may produce small signed-Z values like such cases. Therefore, reporting signed Z scores together with the electrophysiological profile (see Table S2) is likely to be more informative in these cases.

The Mahalanobis distance could not accurately differentiate variants associated with mild versus severe clinical phenotypes. However, for the signed Z score, severe phenotypes occurred at both the GoF and strong-LoF ends, whereas SeLNE-associated variants predominantly had smaller negative signed Z scores, consistent with milder LoF effects. This pattern agrees with earlier functional studies, in which DEE-associated variants showed greater loss of function, often through dominant-negative effects, than variants causing self-limited epilepsy^36^, and in which GoF variants cause early-onset encephalopathy and neurodevelopmental disability without neonatal seizures ^15,43–45^. LoF and GoF variants motivate opposite therapeutic approaches^45–47^. For LoF variants, sodium channel blockers improve seizure control, and early initiation is associated with better developmental outcomes in both self-limited neonatal epilepsy and LoF-associated DEE^46^. Selective Kv7.2/Kv7.3 openers are also in clinical development for epilepsy and other neurological diseases^48–50^. No targeted inhibitor has been developed for clinical use in *KCNQ2* GoF disorders, so mechanism-targeted treatment for GoF variants remains an unmet need. Allele-specific knockdown may offer another option: antisense oligonucleotide (ASO) therapy is in clinical trials for GoF-associated DEE in other channelopathies, including *SCN2A*^51^. Identifying which variants act through GoF is therefore a necessary first step towards developing ASO or other targeted therapies for them. If validated prospectively against clinical treatment-response data, signed z scores could support both treatment selection and therapeutic development.

## Limitations

There are several limitations that need to be considered for this study. First, although the assay models heteromeric Kv7.2/Kv7.3 channels and heterozygous *KCNQ2* expression, HEK293 cells cannot reproduce native neuronal stoichiometry, developmental regulation, subcellular localization, accessory proteins, endogenous channel background or network-level effects. Nevertheless, the use of large control datasets can give confidence that the assay can detect known disease-causing variants. Second, the Mahalanobis distance distribution and the log-likelihood ratio curve were derived from 23 B/LB and 31 P/LP controls. Expanding the control numbers, particularly with additional benign variants, should improve calibration. Third, we had only 11 variants in our independent clinical cohort. Ideally, we would like to test a much larger number to assess the overall clinical utility of the assay. Fourth, phenotype data aggregated from published case reports are subject to ascertainment and reporting bias, so comparison of signed Z score with clinical phenotypes should be seen as suggestive rather than definitive.

In conclusion, this study provides a calibrated electrophysiological framework that translates multidimensional Kv7.2/Kv7.3 functional data into graded ACMG/AMP evidence, with a complementary signed Z score that indicates the direction of dysfunction. Because the approach can combine any number of correlated readouts against curated controls, it could be extended to other channels in which variants affect multiple aspects of channel function, including other neuronal Kv7 channels (*KCNQ5* and *KCNQ3*)^52^ as well as voltage-gated sodium and calcium channels.

## Acknowledgments

We thank Dr. Ole Jensen for providing the double Flp-In plasmids. We also acknowledge support from the Victor Chang Cardiac Research Institute Innovation Centre, funded by the NSW Government.

## Ethics

The study was conducted in accordance with the ethical principles of the Declaration of Helsinki. Ethics approval was granted by the Human Research Ethics Committee of the Royal Children’s Hospital, Melbourne (approval number 125558).

## Data availability

Experimental data used in this study are in supplementary tables. Raw patch-clamp data generated on Nanion Technologies’ Automated Patch-Clamp platform (SyncroPatch 384PE) and analysis code are available from the corresponding authors upon reasonable request.

