## Supplemental Figure 1-2 for "An integrated likelihood-based score for interpretation of heterozygous *KCNQ2* variant dysfunction"

**Supplemental figures**

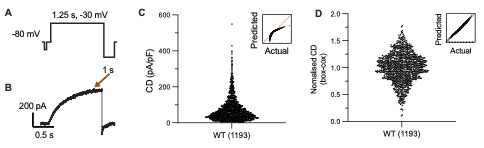

**Figure S1. Automated patch-clamp recording of WT Kv7.2/Kv7.3 current in HEK293 cells.** (A) Voltage protocol used to measure current density, with a depolarizing step from –80 to –30 mV for 1.25s. (B) Representative whole-cell current traces recorded from WT cells, with current density (CD) measured at 1 s during the –30 mV step. (C) Scatter plot of raw CD values recorded from WT cells (n = 1193) and a quantile–quantile (Q–Q) plot displaying the non-normal distribution. (D) Distribution of WT CD values after normalization to the plate mean and Box–Cox transformation (λ = 0.01). The inset Q–Q plot shows the resulting Gaussian distribution.

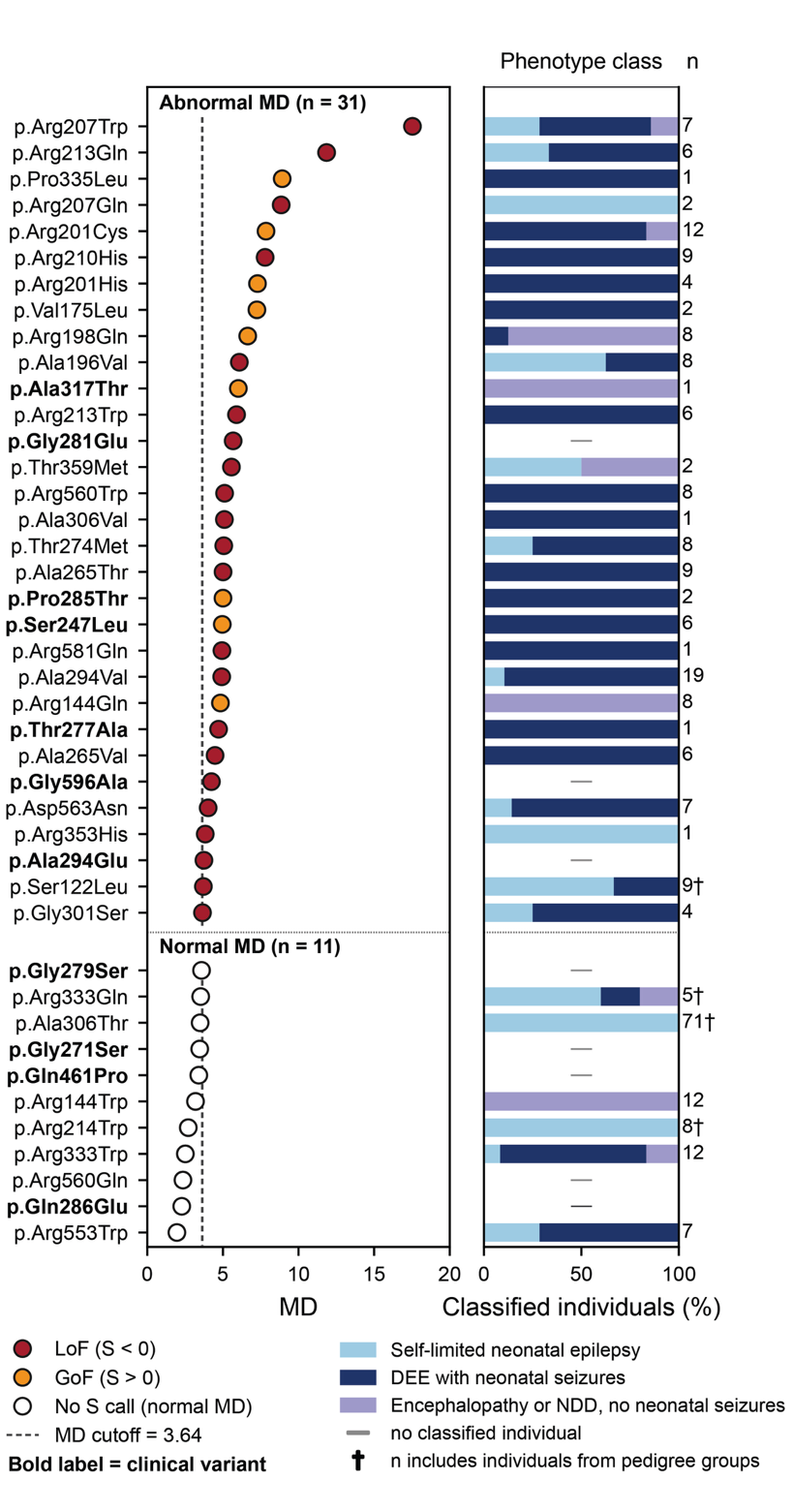

**Figure S2. Mahalanobis distance against reported phenotype classes.** Variants from P/LP reference and clinical set are included and separated as two groups. They are sorted within each group by Mahalanobis distance. Bars shown on the right of each panel are the proportion of each phenotype classes with overall individual count. See Table S7 for detailed phenotype class counts.
